# Estimating reproduction number from pathogen detections and wastewater metagenomic sequencing

**DOI:** 10.64898/2026.12.04.26369658

**Authors:** David Dreifuss, Sheena Conforti, Alexander L. Jaffe, Marlene K. Wolfe, Alexandria B. Boehm, Nicholas Grassly

## Abstract

The reproduction number (*R*) describes the expected number of secondary infections caused by a primary infection, and is a central quantity in epidemic surveillance. *R* is typically estimated from quantitative time series such as case counts, hospitalizations or deaths, and more recently from viral concentrations measured in wastewater by quantitative or droplet digital PCR. However, not all surveillance data are quantitative: some settings provide only detections and non-detections. Others, like metagenomic sequencing, can in addition to detection also yield relative rather than absolute abundances. Here, we develop a Bayesian approach for estimating the time-varying reproduction number, *R*(*t*), from time series of pathogen detections and non-detections, that can also incorporate normalized, deduplicated read counts from metagenomic sequencing. Using simulated detections derived from SARS-CoV-2 wastewater measurements in Zurich, Switzerland, we recover temporal patterns consistent with those inferred from quantitative wastewater and clinical surveillance. We then apply our method to metagenomic data from more than 2,400 wastewater samples from 32 locations across 22 US states. We estimate *R*(*t*) for six viruses from detections alone and compare these estimates with those incorporating normalized read counts, and with estimates from quantitative droplet digital PCR wastewater measurements and clinical surveillance. Our approach shows how, beyond quantitative loads, detections in wastewater and metagenomic sequencing can be used to track transmission dynamics.

## Introduction

Tracking the growth dynamics of a pathogen is a central aim of epidemiological surveillance. These are generally summarized by the reproduction number *R*, a dimensionless parameter describing the expected number of secondary infections from a primary case [1]. If *R >* 1 an outbreak is growing exponentially, while *R ≈* 1 and *R <* 1 respectively indicate that an outbreak is stable or decreasing exponentially [2]. Depending on the setting, the reproduction number can be estimated as a fixed quantity (for example *R*_0_, which describes transmission in a fully susceptible population [3]) or as a quantity that varies over time. It is more common during the progression of an outbreak to estimate the effective reproduction number *R*(*t*), which tracks changes in transmission intensity and is commonly used to assess the effects of seasonality, changes in population behavior, or interventions [4]. These have typically been estimated from time series data of reported cases, hospitalizations, or fatalities [5].

In recent years, wastewater surveillance has become an established approach for monitoring infection dynamics in populations connected to wastewater treatment plants or informal waste drainage systems, using methods such as reverse-transcription quantitative PCR (RT-qPCR) and digital PCR (RT-dPCR) to measure pathogen concentrations across a widening range of targets relevant to public health [6]. Wastewater monitoring offers the promise of tracking pathogens in populations at lower cost, while avoiding some of the biases of traditional clinical surveillance. Following this renaissance of wastewater-based surveillance, computational methods have been successfully developed to estimate *R*(*t*) from time series of pathogen concentrations [7, 8]. Crucially, these methods require quantitative measurements of pathogen nucleic acids. However, important surveillance settings and assays yield only qualitative detection or non-detection outcomes, to which current methods for estimating *R*(*t*) cannot be applied.

Metagenomic sequencing can screen a single wastewater sample for many pathogens at once. Libraries can be enriched for a broad panel of targets using hybrid capture, or sequenced without selecting specific targets. In wastewater, however, human viral nucleic acids make up only a small fraction of the total, which has historically limited sensitivity for detecting individual pathogens [9]. Recent methodological advances focusing either on depletion of non-viral nucleic acids or on increasing the sequencing depth nevertheless demonstrate that both approaches can be deployed at scale [10, 11]. In addition to yielding detections across a potentially large number of pathogens, protocols incorporating unique molecular identifiers (UMIs) can also provide semi-quantitative estimates of target abundance in the samples where the pathogen is detected. However, it remains unknown whether and how metagenomic time series of pathogen detections or semi-quantitative abundance estimates derived from read counts can be used to infer *R*(*t*).

In this study, we close this gap by developing a method to estimate epidemic growth rates and reproduction numbers from time series of pathogen detections. We first validate the method using SARS-CoV-2 surveillance data from Zurich, Switzerland, showing that estimates of *R*(*t*) from simulated presence-absence observations agree with estimates based on quantitative wastewater loads and clinical surveillance data. Using statistical theory and information geometry, we establish the conditions under which *R*(*t*) is identifiable and quantify how much information about it is retained in presence–absence data. Finally, we estimate effective reproduction numbers for six respiratory pathogens (influenza A and B, respiratory syncytial virus, human metapneumovirus, enterovirus D68, and SARS-CoV-2) during the 2025–2026 respiratory virus season using data from 32 sites across the United States from wastewater metagenomic detections alone and from detections plus reads per kilobase of genome per million filtered reads (RPKMF), and compare these with estimates derived from matched RT-dPCR measurements and from clinical surveillance. Overall, our results extend the estimation of *R*(*t*) to new surveillance settings as well as to emerging technologies.

## Results

### Reproduction numbers from binary detections

Where quantitative measurements *x*(*t*) are available as proxy for incidence in an epidemic, such as number of cases, hospitalizations, or wastewater concentrations (Figure 1A), the effective reproduction number *R*(*t*) can be estimated from the time derivative of log *x*(*t*) (Figure 1C). With binary detection data, that link is lost. We show here that if pathogen detection is assumed to follow a standard single-hit saturation model [12] (Figure 1E), a likelihood can be formed that equally identifies *R*(*t*) from the time series of detections. Importantly, the sensitivity of detection does not need to be known or estimated.

**Figure 1:**
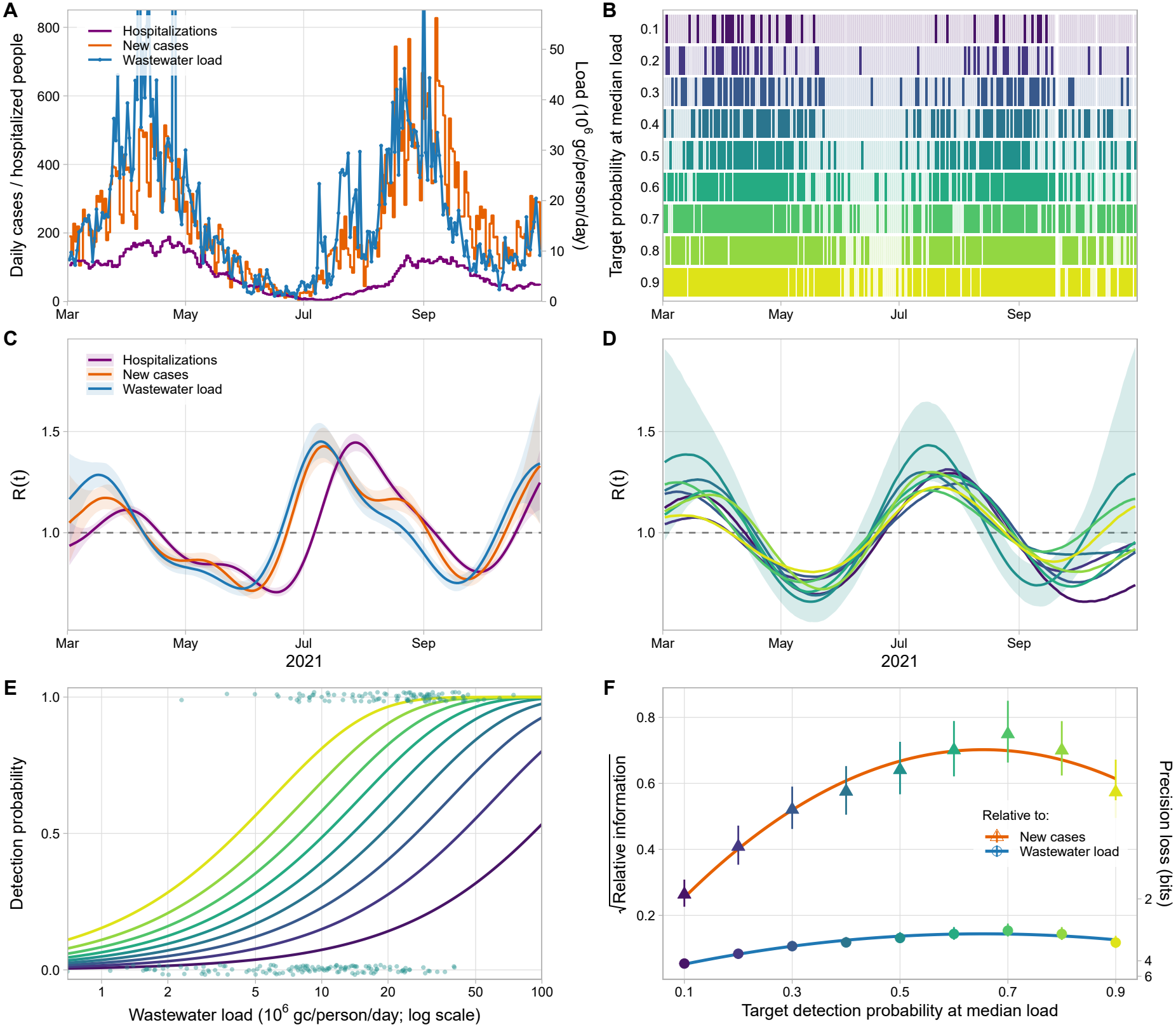
Epidemic dynamics inferred from quantitative and simulated qualitative SARS-CoV-2 surveillance in Zurich, Switzerland. **A** Daily cases and hospital occupancy and wastewater loads, March-October 2021. Extreme loads are clipped for display only. **B** Detections simulated from the loads, at nine sensitivities calibrated to detection probabilities *q* = 0.1, 0.2*,…,* 0.9 at the median load. Dark and pale tiles indicate detections and non-detections, respectively. **C** Posterior median reproduction numbers *R*(*t*) from cases, hospital occupancy and quantitative loads, with 90% credible intervals. **D** Detection-based *R*(*t*) posterior medians. Colors represent fits on the simulated datasets at different sensitivities shown in B., with a 90% credible interval shown only for *q* = 0.5. **E** Detection curves used for simulating B. Points show detections and non-detections for *q* = 0.5. **F** Relative precision of growth-rate estimates from binary detections in the 1 March-1 April 2021 efficiency experiment. Orange and blue curves are quadratic fits for comparisons with cases and quantitative loads, respectively. Point ranges use the sensitivity colors of B, D and E and show pointwise 95% Monte Carlo intervals from resampling; triangles compare with cases and circles with loads.

For validation, we used 240 daily estimates of SARS-CoV-2 RNA load from the Werdhölzli wastewater treatment plant in Zurich, spanning 2 March to 31 October 2021 [13]. In this program, daily loads are calculated by multiplying RNA concentrations measured by droplet-based RT-dPCR by the corresponding daily wastewater volume and dividing by the population served, yielding genome copies per person per day. From the wastewater loads, we simulated binary detection data from a single-hit saturation model, with sensitivity calibrated to probabilities of detection of 0.1, 0.2,…, 0.9 at the median load in the data. For comparison, we also analyzed daily counts of newly reported PCR-confirmed COVID-19 cases and hospital occupancy in the canton of Zurich [14].

We first developed and fitted Bayesian models to estimate *R*(*t*) from clinical case counts, hospital occupancy and quantitative wastewater loads, using observation models tailored to each data source. We validated these models against EpiEstim [4] for the clinical series and EpiSewer [8] for wastewater loads (Supplementary Figure S1). We then implemented a model tailored to presence-absence data. Using only whether SARS-CoV-2 RNA was detected in each simulated sample, this model recovered the same temporal patterns in *R*(*t*) as those obtained from the quantitative wastewater and clinical data (Figure 1C,D).

Using statistical theory and information geometry, we estimate the relative amount of information about *R* carried by each qualitative and quantitative sample. This relative information bounds the precision in estimates of *R*. For binary data, this relative information depends on assay sensitivity (Figure 1E): at low sensitivity the signal is lost, while if sensitivity is too high the signal is saturated (Figure 1F). In our experiment, binary detections retained around 15% of the precision of quantitative loads, corresponding to around 75% of the per-sample precision of clinical cases (Figure 1F).

### Metagenomic sequencing reveals multi-pathogen transmission dynamics

Using our method, we investigated the potential for wastewater viral metagenomic sequencing to reveal transmission dynamics simultaneously across multiple pathogens. We analyzed 2,441 wastewater samples collected at 32 sampling locations across 22 US states between 28 October 2025 and 17 September 2026, using the hybrid-capture viral enrichment panel approach described by Wolfe et al. [10]. The frequency of non-detection varied among viruses (Supplementary Figure S3). We first estimated *R*(*t*) using detections and non-detections alone. To assess what relative abundance added, we fitted a second model that retained the binary detection component and used positive RPKMF values. Both fits used a hierarchical structure to estimate state-specific *R*(*t*) trajectories and a pooled national trajectory. We selected six viruses for which absolute quantitative RT-dPCR wastewater surveillance data were also available in samples of matching dates and locations. We compared sequencing-based *R*(*t*) estimates with those inferred from RT-dPCR as well as clinical surveillance of matching regions (Figure 2).

**Figure 2:**
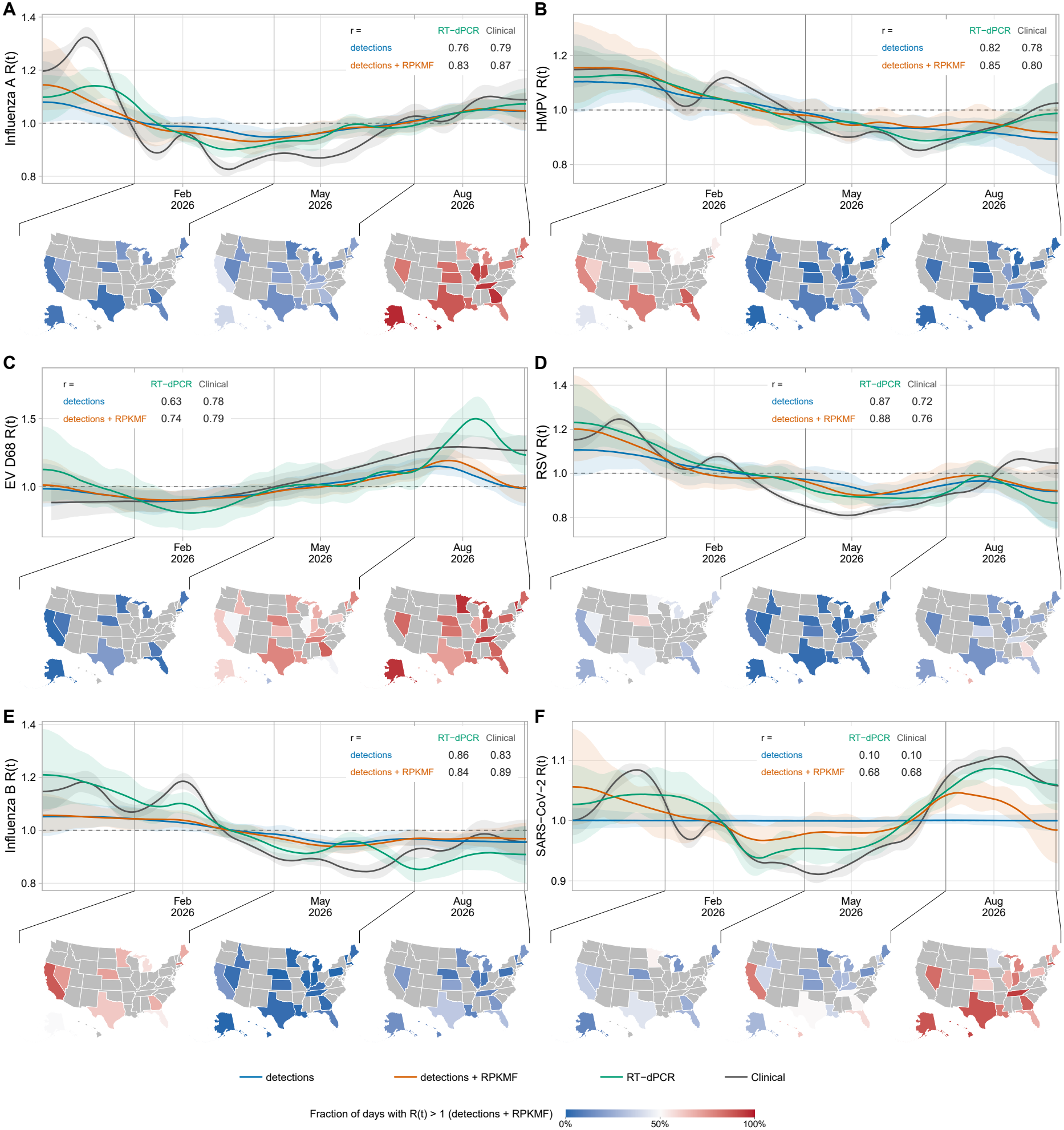
Time-varying apparent reproduction numbers *R*(*t*) estimated from clinical surveillance (gray), wastewater metagenomic detections alone (blue), wastewater metagenomic detections plus RPKMF (orange), and wastewater reverse-transcription digital PCR (RT-dPCR; green). RPKMF is reads per kilobase of genome per million filtered reads. Panels show **A** influenza A, **B** human metapneumovirus, **C** enterovirus D68, **D** respiratory syncytial virus, **E** influenza B and **F** SARS-CoV-2. Lines show posterior medians and shaded bands show pointwise 95% credible intervals. Inset values show the posterior median Pearson correlations between *R*(*t*) trajectories. Maps show the posterior expected fraction of days with state-average *R*(*t*) *>* 1, inferred from fits to detections plus RPKMF, for the first three quarters of 2026, from left to right.

*R*(*t*) estimated from metagenomic sequencing data closely tracked the transmission dynamics inferred from quantitative RT-dPCR measurements and clinical surveillance (Figure 2). Furthermore, metagenomic sequencing provided enough information to estimate local variation in transmission patterns. For one out of the six viruses, detections alone did not provide enough information to estimate *R*(*t*), but adding RPKMF values yielded estimates that closely tracked those from validation data. For influenza A, metagenomic estimates captured the early onset of the 2026 season, consistent with wastewater and clinical estimates. Estimates based on detection only correlated with RT-dPCR and clinical-based estimates at *r* = 0.76 and 0.79, respectively, compared with 0.83 and 0.87 when RPKMF was included (Figure 2A). Sequencing likewise captured the decline in human metapneumovirus (HMPV) transmission from late 2025 into 2026, with correlations of 0.82 and 0.78 for detections alone and 0.85 and 0.80 with detections plus RPKMF (Figure 2B). For enterovirus D68, sequencing-based estimates captured the high transmission in the second and third quarters of 2026, and correlations with RT-dPCR and clinical estimates were 0.63 and 0.78 for detections and 0.74 and 0.79 with detections plus RPKMF (Figure 2C). The reduced transmission of RSV during spring and summer was equally apparent in trajectories across all data sources (Figure 2D), with correlations of 0.87 and 0.72 for detections and 0.88 and 0.76 with detections plus RPKMF. Influenza B remained above the transmission threshold of *R*(*t*) = 1.0 later into the spring than influenza A, correlating with RT-dPCR and clinical estimates at *r* = 0.86 and *r* = 0.83 for detections and *r* = 0.84 and *r* = 0.89 with detections plus RPKMF (Figure 2E). For SARS-CoV-2, by contrast, temporal signal in *R*(*t*) was largely absent from detection-only estimates, which showed weak and highly uncertain correlations with RT-dPCR and clinical estimates (0.10 and 0.10). Incorporating RPKMF alongside detections revealed transmission patterns more consistent with both references, yielding correlations of 0.68 and 0.68, respectively (Figure 2F).

## Discussion

Wastewater-based epidemiology (WBE) is increasingly used to track pathogen infections at the community level. A single sample can capture signals from many people, including those who do not seek care or receive a diagnostic test. Here, we show how WBE can be extended to estimate epidemic growth rates and reproduction numbers from pathogen detections, with the option of incorporating RPKMF from metagenomic sequencing.

Using simulations based on measured wastewater loads in Zurich, we showed that binary observations can recover changes in transmission. Under the single-hit detection model, a constant but unknown assay sensitivity affects the scale of the inferred surveillance signal while leaving its growth rate identifiable. Sensitivity still matters for precision: a series of mostly detections, or mostly non-detections, provides little information about changes in abundance. Between these extremes, the main temporal patterns were recovered across a broad range of simulated sensitivities, and we estimated that wastewater binary data retained close to as much information per sample as clinical counts of new cases.

We showed that wastewater viral metagenomic sequencing can be used to estimate transmission dynamics for several viruses from the same set of samples. We demonstrated that patterns of detections and non-detections alone can often be informative on the reproduction numbers of the studied pathogen. When RPKMF values are also available, we showed that extending the model to allow both changes in detection frequency and variation in relative abundance among positive samples to inform estimates of *R*(*t*) can provide additional information. In our metagenomic data, estimates of *R*(*t*) based on detections alone broadly tracked those from wastewater RT-dPCR and clinical surveillance for five of the six viruses studied. Overall, including RPKMF in the metagenomic model increased the agreement with quantitative estimates. The gain in information was most apparent for SARS-CoV-2: incorporating RPKMF alongside detections recovered temporal variation that was largely absent from the detection-based estimates.

We selected here six viruses for which quantitative wastewater measurements and clinical surveillance were both available for comparison. Such comparisons are not equally feasible for all targets. For example, although clinical testing for EV-D68 is performed, it is neither routine nor standardized across laboratories, and wastewater has become an important source of information on its circulation, allowing us to resolve its biennial seasonality and the climatic and sociodemographic drivers of its timing [15]. In our analysis, detection data alone were sufficient to recover EV-D68 transmission dynamics. This suggests that the method could be applied to pathogens for which clinical benchmarks are sparse or inconsistent. Extending the approach to viruses with less established surveillance could help describe their seasonal dynamics, identify changes in transmission around interventions, and generate hypotheses about interactions among pathogens.

In the derivation of our model and its application to wastewater metagenomic data, we made a number of assumptions that could be challenged. Most importantly, the approach described here assumes that effective detection sensitivity is stable over time. Changes in sampling, laboratory protocols or sample characteristics could alter detection probabilities and be mistaken for changes in pathogen abundance. A strong connection between the data-generating side and the data analysis branch of the wastewater surveillance program is therefore important, and can help identify if and when these changes occur. However, this is not an issue unique to this method: similar assumptions also apply to other surveillance streams, where time trends can be confounded by changes in shedding, case ascertainment or the risk of hospitalization or death following infection. Similarly, we have here for simplicity pooled data from locations of the same state without taking into account possible differences in sensitivity of detection, which could be added to our model as random effects on the intercepts of the linear predictor. Another important assumption in our model is the form of the detection curve. The single-hit response is a generally well motivated mechanistic model of detection, but if it does not hold for the data, then estimating the magnitude of growth rates and reproduction number may require independent calibration of another detection model. For example, studying the effect of false positive detections on the identifiability of reproduction numbers would be an important extension. For metagenomic data, this could additionally come with studying the robustness of estimates to different thresholds for positive detection.

Beyond the present results, our framework could also be useful for environmental surveillance programs that primarily report detections. Passive sampling with Moore swabs, for example, can establish that a pathogen is present but make its concentration in the sampled water difficult to infer. Culture-based surveillance, which is ubiquitous for surveillance of bacteria such as *Salmonella typhi*, and environmental poliovirus surveillance based on virus isolation and molecular typing illustrate typical settings where our approach could be promising. Taken together, our results extend reproduction number estimation to metagenomic sequencing of wastewater and to surveillance data that report only whether a pathogen was detected. Because this requires no knowledge of assay sensitivity, the approach can be applied retrospectively to existing detection records, and prospectively to programs that cannot support absolute quantitative measurements.

## Acknowledgments

Thank you to WWTP staff who assisted with sample collection. Thank you to Adrian Lison, Constantin Ahlmann-Eltze, Amy Dighe, David Jorgensen and Darlan da Silva Candido for the useful and interesting discussions. We used OpenAI Codex (GPT-5.5, GPT-6.1 and GPT-6.2) to suggest wording and revise portions of the manuscript.

## Author contributions

Conceptualization: D.D., S.C. Methodology: A.B., M.W., A.J. Software: D.D. Validation: A.B., M.W., D.D., N.G. Formal analysis: D.D. Investigation: D.D. Resources: A.B., M.W., N.G. Data curation: S.C., A.J., A.B., M.W. Writing – original draft: D.D. Writing – review and editing: S.C., A.B., A.J., M.W., N.G. Visualization: D.D. Funding acquisition: A.B., M.W., N.G.

## Data availability

The processed wastewater metagenomic data for the six targets are available at https://doi.org/10.25740/wv720gm7050 under the CC BY-NC 4.0 license. The code used to reproduce the analyses and figures is available at https://github.com/dr-david/restim-paper-code.

## Supplementary Materials

## Materials and Methods

### Renewal model, growth-rates and estimation from quantitative data

We describe transmission using a renewal model [16]. Let *I*(*t*) denote expected infection incidence at time *t*, and let *g*(*τ*) be a fixed generation-interval probability density, where *τ* is the time between a primary infection and a secondary infection. In the absence of external introductions, incidence satisfies

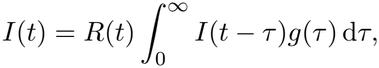

where *R*(*t*) is the instantaneous effective reproduction number. The integral represents the total infectiousness contributed by previous infections, weighted by the generation-interval distribution.

For a positive, differentiable incidence trajectory, define the instantaneous growth rate as

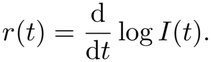

When growth is approximately constant over the generation intervals contributing to transmission at time *t*, we have the relationship

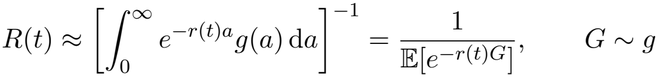

allowing to transform growth rates into reproduction numbers and vice-versa [2].

For quantitative surveillance, the observable case numbers, hospitalization or wastewater loads are a random function with expected

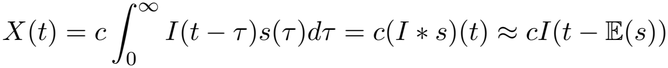

Here, *c* represents the case ascertainment fraction, the probability of hospitalization, or the average pathogen load shed per infection, depending on the surveillance signal. The density *s*(*τ*) describes the corresponding delay from infection to case detection, hospitalization, or shedding, and *∗* represent the convolution product. We assume that both *c* and *s* remain constant over time. The approximation follows from a first-order Taylor expansion around the mean delay E(*s*).

The growth rates and thus reproduction numbers are therefore identifiable from *X*(*t*)

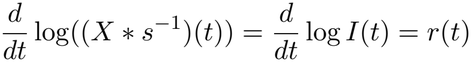

In the following, we do not explicitly account for convolution with the delays *s* and estimate apparent growth rates and reproduction numbers on the surveillance observation timescale.

### Identifiability of growth rates and reproduction numbers from detection data

We next consider whether the apparent growth rate of the surveillance intensity *X*(*t*) can be recovered when observations record only pathogen detection or non-detection. Under a single-hit saturation model with an unknown, time-independent sensitivity parameter *k >* 0, the probability of detection is

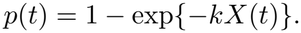

Applying the complementary log–log transformation gives

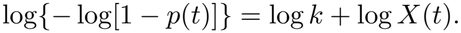

Although *k* and the absolute scale of *X*(*t*) cannot be identified separately, the unknown sensitivity contributes only an additive constant. Differentiating therefore yields

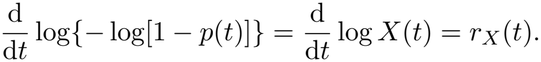

Thus, the temporal trajectory of detection probability identifies the same apparent growth rate that would be obtained from quantitative measurements of *X*(*t*). Applying the generation-interval relationship described above then gives the corresponding apparent reproduction number under the locally exponential approximation.

In practice, *p*(*t*) is not directly observed but is inferred from the time series of binary outcomes using the temporal models described below.

### Bayesian models for growth rates and reproduction numbers

We formulate the observation models in terms of a latent linear predictor trajectory *η*(*t*), related to the instantaneous growth rate *r*(*t*) by

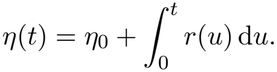

Each data source is fitted separately, using an observation model appropriate for its measurement scale.

For binary detections, we use a Bernoulli likelihood with a complementary log–log link,

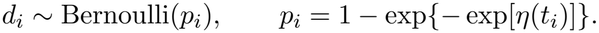

For quantitative data, we use an exponential transformation, *µ_i_* = exp[*η*(*t_i_*)], to relate the predictor to the measurement scale. Continuous measurements, such as wastewater loads, are modeled using a robust Student-*t* likelihood with residual scale proportional to *µ_i_*, while case and hospitalization counts can be modeled using a negative-binomial likelihood:

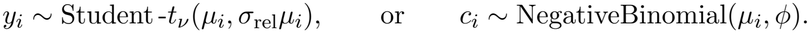

The negative-binomial distribution has variance *µ_i_* +*µ_i_*^2^*/ϕ*. For sequencing-abundance data with excess zeros, we additionally use a zero-inflated lognormal observation model, described below. Time-independent measurement scales and assay sensitivities are absorbed into the intercept.

To model temporal variation in transmission dynamics, we place a Gaussian-process prior on *r*(*t*), with covariance kernel controlling the magnitude and timescale of growth-rate fluctuations, and obtain *η*(*t*) by numerical integration. As a computationally efficient alternative to the full rank Gaussian-process, we model *η*(*t*) using Bayesian natural cubic splines, which allows to compute *r*(*t*) analytically:

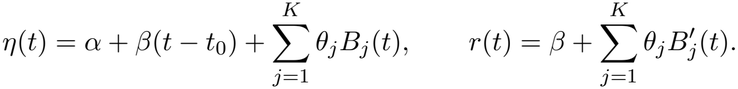

We regularize the spline trajectory using a prior that penalizes its integrated squared curvature,

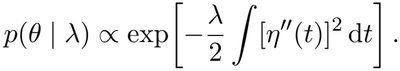

Because *η^′′^*(*t*) = *r^′^*(*t*), this prior discourages rapid changes in growth rate. The smoothing strength *λ* is inferred from the data, while the intercept and linear trend receive separate priors.

For data from multiple locations, we use hierarchical extensions that separate shared temporal variation from local deviations:

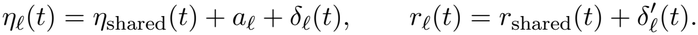

Here, *a_ℓ_* represents a location-specific intercept, while *δ_ℓ_*(*t*) comprises a local linear trend and a spline using the same basis as the shared trajectory. Zero-centered Gaussian priors partially pool these deviations towards zero, allowing locations with limited data to borrow information from the shared trend. Local deviations are constrained to sum to zero across locations at each time.

We fit the models in NumPyro using the No-U-Turn Sampler and assess convergence using *R̂*, effective sample sizes, and divergent transitions. Posterior growth-rate draws are transformed into reproduction numbers using the specified generation-interval distribution.

We used OpenAI Codex (GPT-5.5, GPT-6.1 and GPT-6.2) to assist in writing the code and performing the analyses.

### Validation using Swiss SARS-CoV-2 data

We obtained SARS-CoV-2 RNA wastewater surveillance data for the Werdhölzli treatment plant in Zurich from the WISE dashboard [13]. We used the viral loads (normalized to genome copies per person per day), derived from RT-dPCR measurements. For each date, we took the median of the available SARS-N1 RNA and SARS-N2 RNA load measurements. Daily reported COVID-19 case counts and hospital occupancy for the canton of Zurich were obtained from OpenZH [14]. We selected the 1 March to 31 October 2021 period retaining 240 complete observations. All analyses assumed a gamma generation interval distribution with mean 5 days and standard deviation 2 days. We did not correct for shedding load profiles, infection to testing delays or infection to hospitalization delays.

We fitted EpiEstim version 2.2-5 [4] separately to the case and hospital occupancy series, using a Poisson renewal likelihood and a fixed generation interval distribution. The analysis assumed constant *R* within overlapping 28-day windows, updated daily, with a Gamma(shape = 1, rate = 0.2) prior, and outputted the exact Gamma posterior for each window. The clinical series retained all 245 calendar days from 1 March to 31 October. We supplied an additional 56 days of clinical observations, from 4 January to 28 February, to cover the first 28-day window and the earlier observations contributing to infectiousness within it. We then backshifted the estimated posterior trajectory by half the width of the window, 13.5 days [17].

We fitted EpiSewer version 0.0.4 [8] to the quantitative wastewater loads divided by their temporal median to obtain estimates of *R*(*t*). We specified a shedding profile with point mass at zero, zero sewer residence time, and unit flow and load-per-case factors. The model used gamma observation noise with an inferred coefficient of variation and the default GP prior on *R*(*t*). We ran four chains, each with 1,000 warmup iterations and 1,000 retained draws.

We independently fitted our above described GP *R*(*t*) models to the three quantitative series. Each series was divided by its median and modeled with a Student-*t* likelihood described above. We placed a Gaussian-kernel GP prior on daily growth rates, with a fixed 28-day length scale, and integrated growth to obtain *η*(*t*). The GP mean had a 𝒩(0, 0.08^2^) prior and its amplitude had a LogNormal(log 0.05, 0.6^2^) prior. The initial linear predictor had a 𝒩(0, 1) prior; the relative observation scale had a LogNormal(log 0.2, 0.35^2^) prior; and the degrees of freedom were *ν* = 2 + *z*, with *z ∼* LogNormal(log 10, 0.9^2^). We ran four NUTS chains in NumPyro, each with 750 warmup iterations and 750 retained draws, and a target acceptance probability of 0.99.

### Simulation and inference from binary detections

From the observed daily wastewater loads *L_i_*, we generated binary datasets under the single-hit detection model,

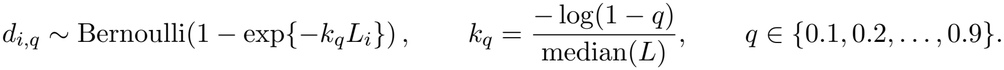

Here, *q* is the detection probability at the median observed load. We generated one series per sensitivity, with one Bernoulli outcome per observed sampling date. Each binary series was fitted independently using the previously described model for binary data, using the same daily GP growth-rate prior, fixed 28-day length scale and sampling settings as the main quantitative analysis, together with a Bernoulli likelihood and complementary log-log link. The detection intercept had a *N* (0, 2^2^) prior.

### Quantifying information about *R*

To compare the information about epidemic growth contained in different data sources, we selected a period of approximately constant growth (1 March to 1 April 2021). We empirically evaluated the variance in estimates of *r̂* as a function of sample size for estimates based on cases, wastewater loads, and binary detection data. The complete data comprised 31 daily wastewater observations and 8,073 reported cases. We generated 200 bootstrap samples of each data type, resampling at various sample sizes, generating in each case simulated detections at *q* = *p*(median load) between 0.1 and 0.9. We estimated *r* on each resampled and simulated dataset using log-linear growth models for quantitative data and a complementary log-log link for binary data, and computed the sample variance of *r̂* over the 200 bootstrap samples.

For a regular estimator based on *N* independent observations, we use the classical approximation

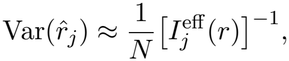

where 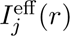 denotes effective information per observation [18]. This approximation implies variance convergence rate of *N^−^*^1^, which we assessed by plotting the estimated variance vs sample size on a log-log scale (Supplementary Figure S2). We compared empirical variances between estimators at matched sample sizes to quantify relative efficiency, interpreted as relative effective information per sample,

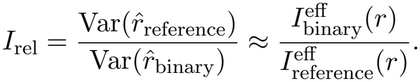

Under these assumptions, the reference-equivalent sample size is *N*_eff_ = *NI*_rel_. We reported 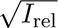 as relative precision and expressed precision loss as *−* log_2_(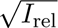) bits. Under a common growth-rate target and a fixed generation-interval distribution, the delta method gives the same relative precision for *R* as for *r*.

### Application to metagenomic data

We analyzed metagenomic sequencing results from 2,441 wastewater samples collected at 32 sampling locations across 22 US states between 28 October 2025 and 17 September 2026, using the broad viral capture panel approach described by Wolfe et al. [10] with modification. The sample pre-processing and laboratory processing were identical to the approach described by Wolfe et al. [10]. However, the bioinformatic analysis differed as follows: once generated, raw reads were processed using an updated version of fastp (v1.3.6) [19], retaining default parameters and passed to an updated version of HUMID (v1.0.5) [20] for deduplication. However, prior to HUMID processing, we performed a correction step of unique molecular identifiers (UMIs) that were introduced during library preparation. We first identified UMIs that deviated from the known set – usually containing an undetermined N base – and when unambiguous, corrected them to match their closest representative. Reads for which UMIs could not be unambiguously corrected were removed. Sequence headers were modified to ensure that HUMID could recognize both forward and reverse UMIs during the deduplication process. Finally, prior to deduplication, we re-oriented some reads such that clusters could be formed across complementary strands of the same molecule, reducing instances where these strands formed distinct clusters. Within each cluster, a representative read was selected based on highest average read quality. rRNA and host read removal were performed as originally described in Wolfe et al. [10]. Finally, processed read sets were passed to EsViritu (program v1.2.1, database v3.2.4) [21] for viral identification and quantification.

From EsViritu results, we selected influenza A, human metapneumovirus (HMPV), enterovirus D68 (EV-D68), respiratory syncytial virus (RSV), influenza B and SARS-CoV-2. For each virus, we analyzed both binary detection outcomes, defined as at least one read matching the selected pathogen, and semi-quantitative RPKMF values calculated from deduplicated reads. Quantitative zeros were retained, and missing measurements were not treated as non-detections.

For a direct comparison, we used quantitative wastewater measurements obtained by droplet-based RT-dPCR [22] for the same sampling dates and locations, and for the same targets. For additional comparison, we recovered clinical case counts for the same targets during the same period, matching the geographical catchments as closely as possible. We recovered weekly influenza A- and B-positive laboratory test counts at the state resolution from CDC FluView [23], and weekly detection counts for HMPV, RSV and SARS-CoV-2 at the HHS region resolution from the National Respiratory and Enteric Virus Surveillance System (NREVSS) [24]. For EV-D68, we used pooled weekly positivity data from the New Vaccine Surveillance Network (NVSN) [25]. Because exact positive counts were unavailable in the NVSN export, we reconstructed approximate effective counts by multiplying the reported positivity percentages by the numbers enrolled and rounding to the nearest integer.

We fitted each surveillance dataset separately, using the hierarchical Bayesian splines framework described above. Metagenomic detections were modeled using a Bernoulli likelihood and a complementary log-log link. RPKMF values and RT-dPCR measurements were fitted using zero-inflated lognormal likelihoods, where the probability of nonzero values followed the same complementary log-log relationship with the linear predictor as in the detection model. Weekly clinical counts were modeled using negative-binomial likelihoods, except the pooled NVSN positivity series which was fitted using a beta-binomial likelihood with a complementary log-log link.

Hierarchical models included a shared temporal component and local deviations by state for all wastewater models and for influenza A and B clinical counts, and by HHS region for HMPV, RSV and SARS-CoV-2 clinical counts. We fitted EV-D68 clinical positivity as a single pooled series. All splines used the same knot grid, with a maximum spacing of 21 days and a 14-day time scale for the curvature penalty. The shared intercept and linear growth term had *N* (0, 2^2^) and *N* (0, 0.08^2^) priors, respectively. The shared curvature scale had a half-normal prior with scale 0.5 for wastewater models and 0.05 for clinical models. The scale of local intercept deviations had a half-normal prior with scale 0.75. In wastewater models, the scales of local linear growth and curvature deviations had lognormal priors with medians 0.02 and 0.25, respectively, and a log-scale standard deviation of 1 for both. In hierarchical clinical models, the corresponding priors were half-normal with scales 0.02 and 0.025, respectively. In the zero-inflated lognormal models, the shared log standard deviation of positive measurements and the shared zero-gate parameter had *N* (0, 0.7^2^) and *N* (0, 1) priors, respectively. The scales of their local deviations had half-normal priors with scales 0.5 and 0.75, respectively. In the negative-binomial models, the shared log concentration parameter had a *N* (log 10, 1) prior, and the scale of its local deviations had a half-normal prior with scale 0.5. The pooled beta-binomial model used a *N* (log 100, 1.5^2^) prior for the log concentration parameter.

After fitting, we converted posterior growth rates to *R*(*t*) using the same gamma generation-interval distribution for all surveillance streams for each virus. For influenza A, we used a mean of 3.2 days and a standard deviation (SD) of 2.1 days, and for influenza B we used a mean of 3.0 days and SD of 2.1 days [26]. For HMPV, we used a mean of 5.2 days, SD of 3.26 days [27]. For RSV, we used a mean of 5.1 days and SD 3.1 days [28]. For EV-D68, we used a mean of 5.0 days and an assumed SD of 2.6 days [29]. For SARS-CoV-2, we used a mean of 3.2 days [30], and assumed an SD of 1.5 days.

We quantified agreement between estimation methods using Pearson correlations between their overall *R*(*t*) trajectories over the daily observation period common to all four methods for each virus. We independently sampled 4,000 complete trajectories from each method’s posterior, calculated the correlations for each sampled pair, and summarized their distributions using posterior medians and equal-tailed 95% credible intervals.

We used the fits to detections plus RPKMF to summarize geographic variation in transmission inferred from metagenomic sequencing during the first three quarters of 2026. Within each joint posterior draw *b*, we recovered daily reproduction numbers for each state *R_s_*^(^*^b^*^)^(*t*). For state *s* and quarter *q*, we then calculated the posterior expected fraction of supported calendar days with *R*(*t*) *>* 1:

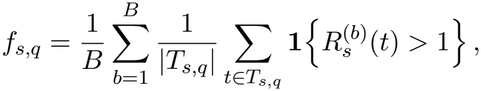

where *B* is the number of posterior draws and *T_s,q_* is the common observed calendar of the contributing locations within that period.

## Supplementary figures

**Supplementary Figure S1:**
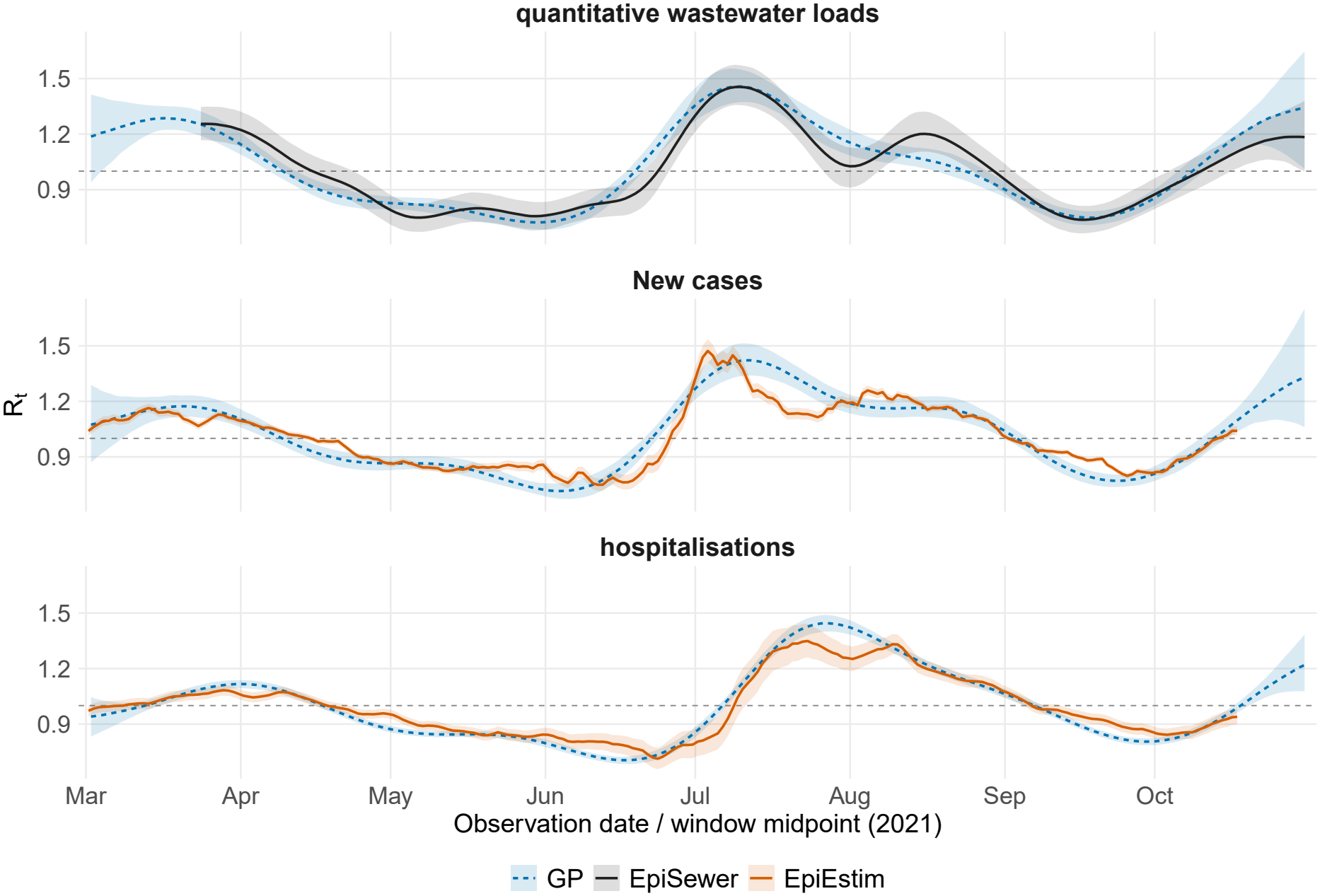
Comparison of reproduction-number estimates for Zurich, March– October 2021. Lines show posterior medians and shaded bands show pointwise 90% credible intervals. GP estimates use a Gaussian kernel with a fixed 28-day length scale. Quantitative wastewater estimates are compared with EpiSewer [8], using a day-zero point-mass shedding profile; case and hospital estimates are compared with EpiEstim [4]. EpiEstim uses 28-day windows plotted at their midpoints, 13.5 days before their end dates. The nominal generation-interval mean and standard deviation are 5 and 2 days for all methods.

**Supplementary Figure S2:**
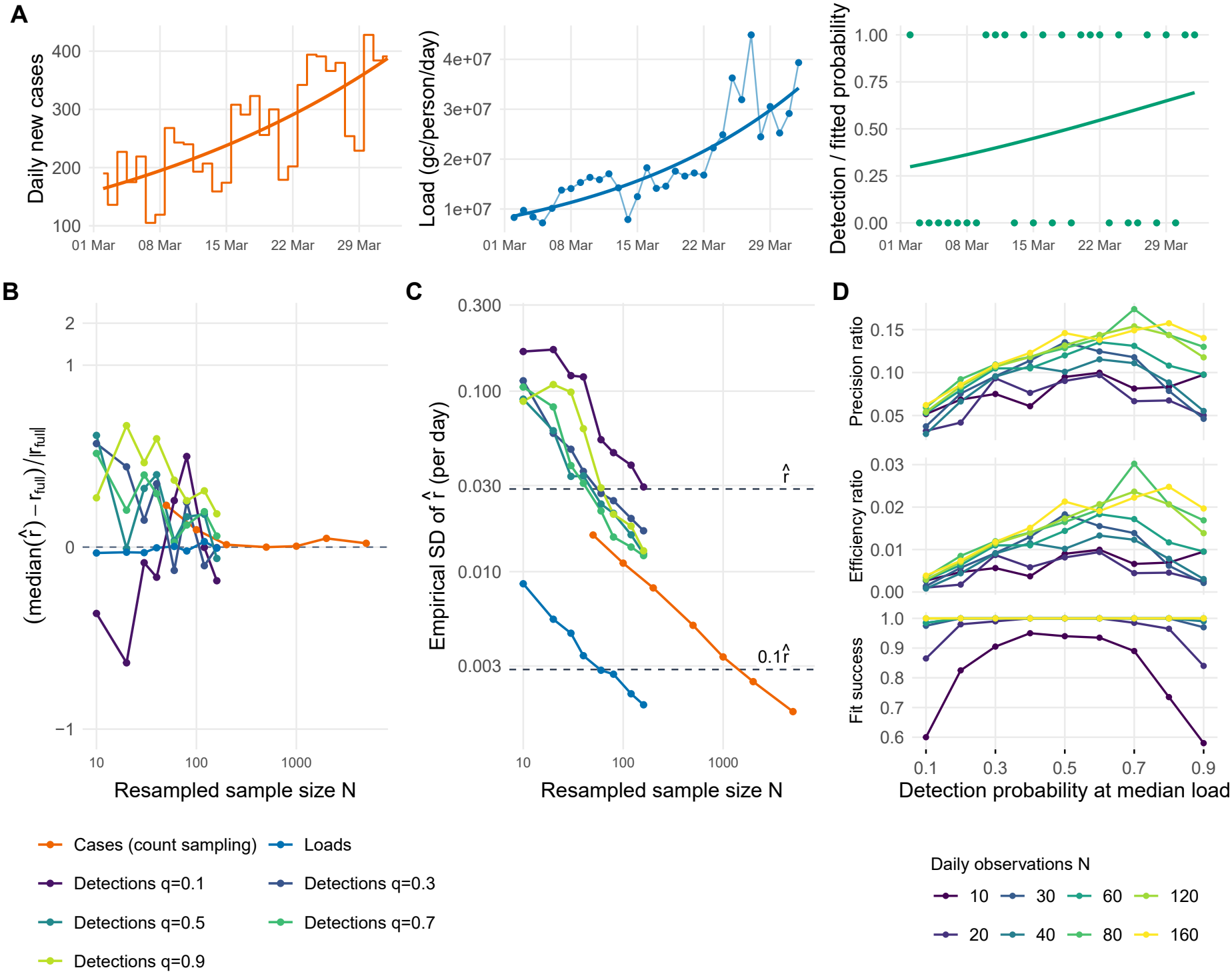
Sampling efficiency of growth-rate estimates from clinical cases, quantitative wastewater loads, and simulated binary detections in the 1 March–1 April 2021 experiment. A, observed cases, loads and *q* = 0.5 detections with fitted constant-growth models. B, median relative error of *r̂* against each channel’s full-data fit across *B* = 200 resamples; triangles mark errors beyond the displayed range. C, empirical standard deviation of *r̂* across the same resamples. Dashed lines mark the full-data clinical estimate *r̂* and 0.1*r̂*. Sample size counts resampled clinical cases for the clinical curve and daily observations for loads and detections. D, relative precision and relative efficiency of detections versus quantitative loads, and the fraction of successful complementary log–log fits, across sensitivities and sample sizes.

**Supplementary Figure S3:**
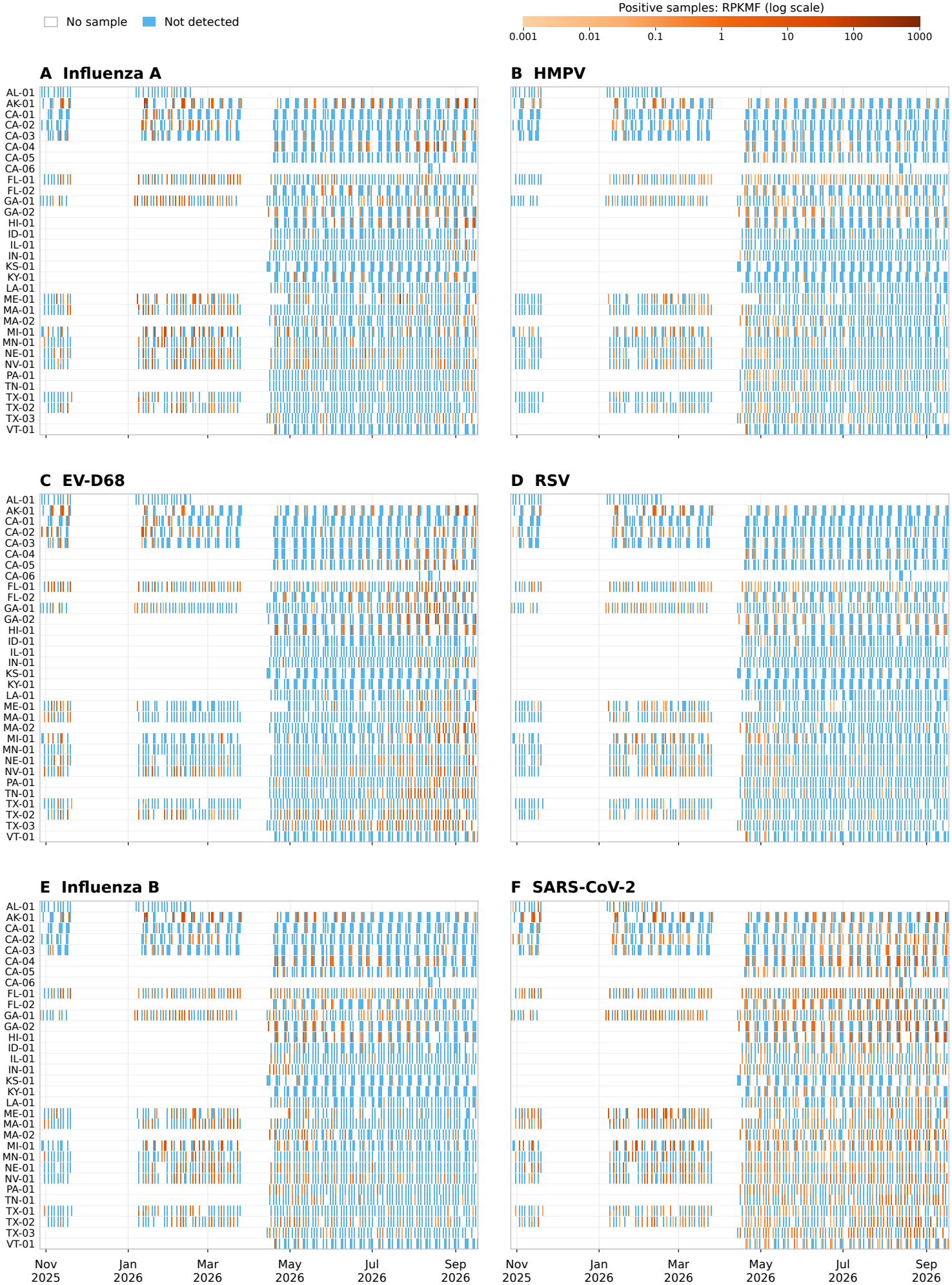
Metagenomic sequencing detections for the six viral targets analyzed: A influenza A, B human metapneumovirus, C enterovirus D68, D respiratory syncytial virus, E influenza B and F SARS-CoV-2. Each panel shows 2,441 samples collected at 32 locations across 22 US states between 28 October 2025 and 17 September 2026. For positive samples, colors indicate RPKMF (reads per kilobase of genome per million filtered reads).

